# Integrating network toxicology with single-cell and spatial transcriptomics to prioritize MMP2 as a candidate BDE-183 target in endometriosis

**DOI:** 10.64898/2026.12.23.26371383

**Authors:** Kaini Zhou, Zhitong Zeng, Rongwei Huang, Rentang Chen, Zhenfeng Liang, Jiading Mo

**Affiliations:** Department of Pathology, Jinhua People’s Hospital, Jinhua 321000, Zhejiang, China; Institute of Aging and Regenerative Medicine, Jinan University, Guangzhou 510632, Guangdong, China; Department of Gastroenterology, Dongguan Binhaiwan Central Hospital (Dongguan Hospital–Nanfang Hospital, Southern Medical University), Dongguan 523903, Guangdong, China; Department of Laboratory Science, Dongguan Binhaiwan Central Hospital (Dongguan Hospital–Nanfang Hospital, Southern Medical University), Dongguan 523903, Guangdong, China; Department of Pathology, Dongguan Binhaiwan Central Hospital (Dongguan Hospital–Nanfang Hospital, Southern Medical University), Dongguan 523903, Guangdong, China

## Abstract

Higher concentrations of BDE-183 in adipose tissue have been associated with deep infiltrating endometriosis. The molecular basis of this association remains unclear. We compared predicted BDE-183 targets with bulk, single-cell and spatial transcriptomic data from endometriosis. Of 375 candidate targets, 42 overlapped with both differentially expressed genes and a disease-associated coexpression module. An elastic net model retained seven genes for comparison. In peritoneal lesions, fibroblasts ranked highest for *MMP2* expression when cell types were compared using the median of donor-level means. *MMP2* also showed the strongest correlation with extracellular matrix (ECM) scores among the seven candidates in both lesion sections after adjustment for technical covariates (Spearman ρ = 0.448 and 0.240). In the bulk discovery cohort, *MMP2* expression was higher in endometriosis (log2 fold change = 1.101, adjusted *P* = 3.95 × 10⁻⁸). Among eight donors with paired samples, mean log-normalized expression was 0.452 higher in peritoneal lesions than in eutopic endometrium, with higher lesion expression in six donors. These findings prioritize *MMP2* among predicted BDE-183 targets for studies of stromal remodeling in endometriosis.

## Introduction

Endometriosis is characterized by endometrial-like tissue outside the uterus and can cause pain and infertility. Lesion remodeling involves epithelial, stromal, vascular and immune cells [1]. BDE-183 is a polybrominated diphenyl ether congener. Higher adipose concentrations of BDE-183 were associated with deep infiltrating endometriosis in a case–control study [2]. The molecular targets that might link this exposure to lesion remodeling remain unclear.

Lesion remodeling involves NF-κB-dependent expression of matrix metalloproteinases (MMPs) during epithelial–stromal interactions and changes in fibrotic cell states associated with platelet signaling [3,4]. Cell populations and transcriptional states vary across endometriotic tissues [5,6]. This variation makes it important to identify which cells express candidate genes and whether expression changes recur across datasets.

We used bulk transcriptomes to screen predicted BDE-183 targets for association with endometriosis. We then compared candidate gene expression across cell types and examined its relationship with extracellular matrix (ECM) remodeling programs within lesions. These comparisons guided the selection of a candidate for molecular docking (Fig 1).

**Fig 1.**
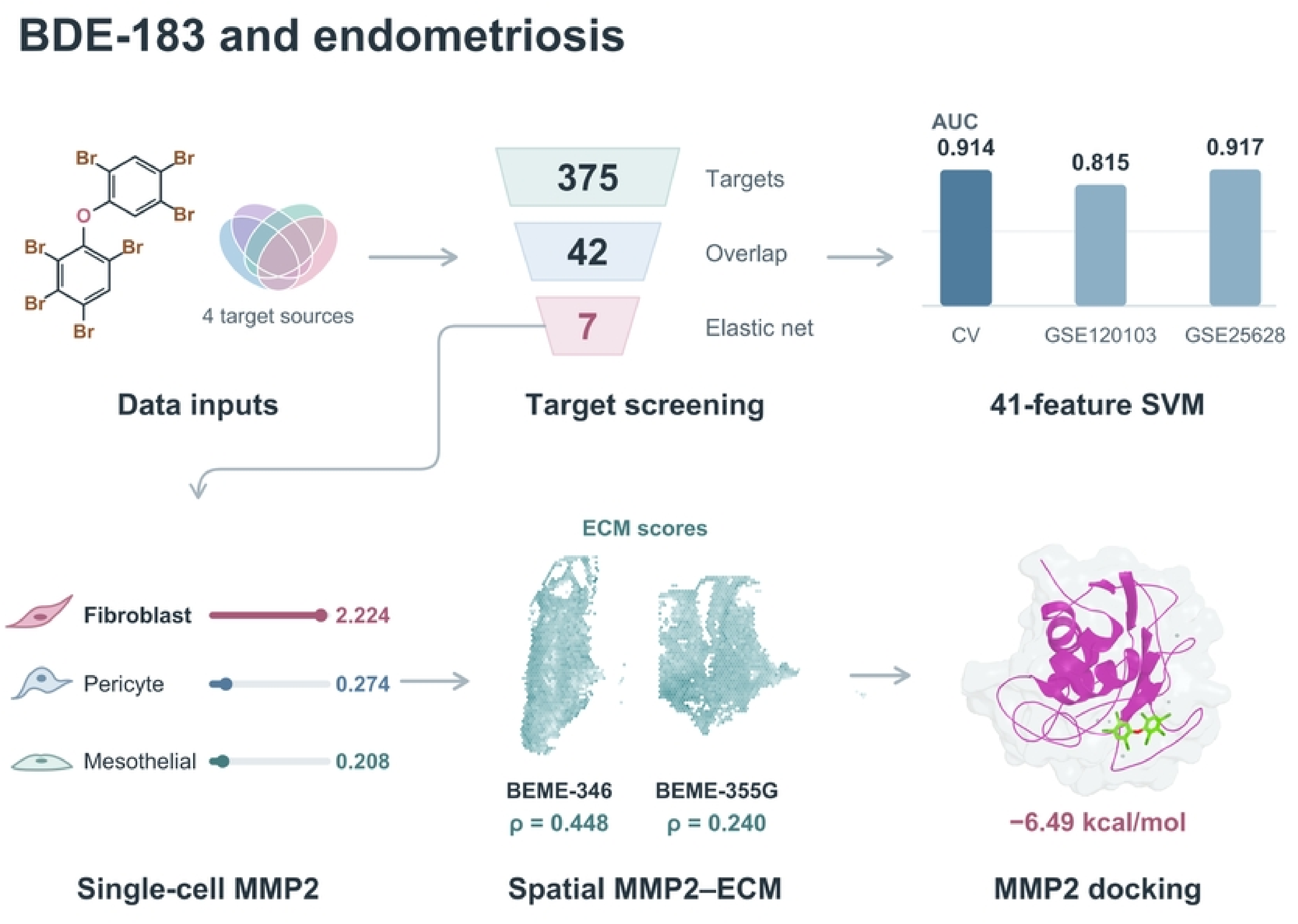
Study workflow and prioritization of MMP2. Four sources yielded 375 distinct candidate targets. Of these, 42 were both differentially expressed in the discovery cohort and members of the disease-associated coexpression module. The classifier comparison used the 41 genes measurable in all three model cohorts. We selected the support vector machine (SVM) by mean area under the receiver operating characteristic curve (AUC) across discovery cross-validation and two external cohorts. A separate elastic net model retained seven candidates for single-cell and spatial analysis. The single-cell panel shows the median of donor mean MMP2 expression in peritoneal lesions by cell type. Spatial panels show extracellular matrix (ECM) program scores and within-section Spearman correlations between MMP2 expression and ECM scores after adjustment for sequencing depth and mitochondrial RNA percentage. The final panel shows a representative predicted pose for BDE-183 in MMP2 and its AutoDock Vina score.

## Materials and methods

We used bulk transcriptomes from GSE51981 for discovery and GSE120103 and GSE25628 for external model assessment. GSE179640 provided single-cell RNA sequencing data, and GSE213216 provided two Visium tissue sections. Additional bulk and single-cell datasets were used to compare expression across tissues (Table 1). We obtained the datasets from the Gene Expression Omnibus (GEO) [7]. The discovery data were originally published in a study of the molecular classification of endometriosis [8]. We used donors as the units of biological replication for tissue comparisons. Cells and spatial spots were used to characterize expression within tissues.

**Table 1.**
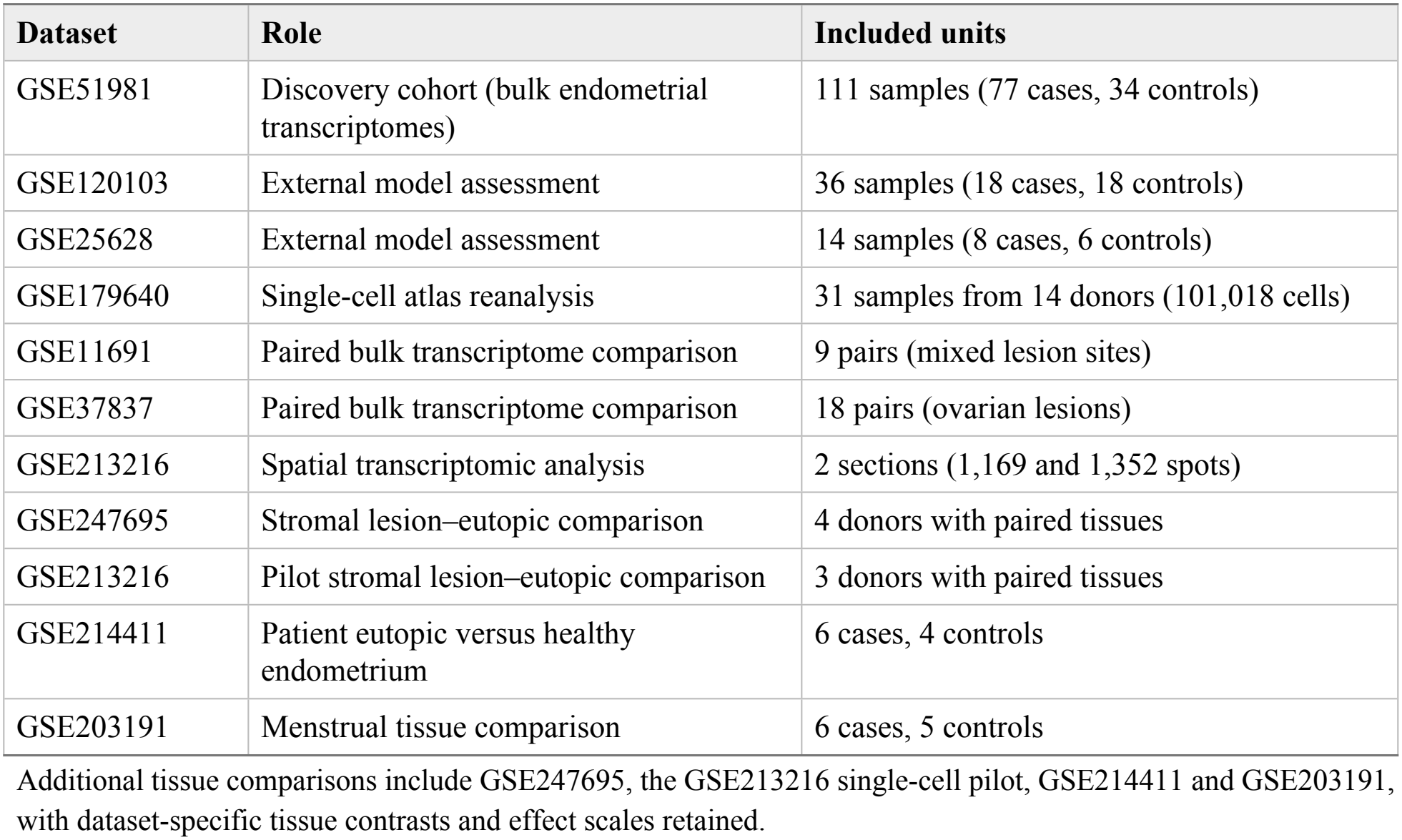
Datasets and analytical roles.

| **Dataset** | **Role** | **Included units** |
|---|---|---|
| GSE51981 | Discovery cohort (bulk endometrial transcriptomes) | 111 samples (77 cases, 34 controls) |
| GSE120103 | External model assessment | 36 samples (18 cases, 18 controls) |
| GSE25628 | External model assessment | 14 samples (8 cases, 6 controls) |
| GSE179640 | Single-cell atlas reanalysis | 31 samples from 14 donors (101,018 cells) |
| GSE11691 | Paired bulk transcriptome comparison | 9 pairs (mixed lesion sites) |
| GSE37837 | Paired bulk transcriptome comparison | 18 pairs (ovarian lesions) |
| GSE213216 | Spatial transcriptomic analysis | 2 sections (1,169 and 1,352 spots) |
| GSE247695 | Stromal lesion–eutopic comparison | 4 donors with paired tissues |
| GSE213216 | Pilot stromal lesion–eutopic comparison | 3 donors with paired tissues |
| GSE214411 | Patient eutopic versus healthy endometrium | 6 cases, 4 controls |
| GSE203191 | Menstrual tissue comparison | 6 cases, 5 controls |

Additional tissue comparisons include GSE247695, the GSE213216 single-cell pilot, GSE214411 and GSE203191, with dataset-specific tissue contrasts and effect scales retained.

### Chemical target collection and differential expression in the discovery cohort

We compiled BDE-183 target records from SwissTargetPrediction, TargetNet, the Comparative Toxicogenomics Database (CTD) and PharmMapper. These resources provide similarity-based predictions, target profiles, curated toxicogenomic associations and pharmacophore matches [9–12]. We standardized the entries to gene symbols and removed duplicates. The union of the four lists formed the candidate target set, with each gene linked to its source or sources.

We used the GSE51981 series metadata to select endometrial samples from individuals with endometriosis and controls without uterine or pelvic pathology. We aggregated probes by gene using the platform annotation. For each gene, we fitted an ordinary least-squares model with an intercept and disease status as the only predictor. Differential expression required a Benjamini–Hochberg-adjusted *P* < 0.05 and an absolute log2 fold change > 0.585.

### Coexpression networks and functional annotation

We constructed a signed coexpression network in Python using the weighted gene coexpression network analysis (WGCNA) framework [13]. We partitioned the 8,000 genes with the highest median absolute deviation into eight blocks using MiniBatchKMeans. We calculated topological overlap and identified modules by dynamic tree cutting (minimum module size = 30, deepSplit = 2). Modules with eigengene correlations of r ≥ 0.75 were merged. We used a soft-thresholding power of 2 and selected the module whose eigengene had the strongest positive correlation with disease status. Candidate genes were the intersection of the differentially expressed genes (DEGs), the selected module and the combined BDE-183 target list.

We annotated the 42 candidates using an external enrichment table with 1,057 records for Gene Ontology (GO) and the Kyoto Encyclopedia of Genes and Genomes (KEGG) [14,15]. We retained the original adjusted P values and gene ratios. After prioritizing *MMP2* using single-cell and spatial data, we selected ten terms from each GO ontology and ten KEGG pathways to illustrate functional themes among the candidates. The original platform, background gene set and annotation settings were unavailable. The full enrichment table and annotation review are in Dataset S2 in S1 File.

### Predictive modeling and interpretation

Of the candidates, 41 were measurable in all three model cohorts. We standardized expression to z scores within each cohort. Model pipelines included median imputation and scaling. We compared 127 configurations from 11 algorithm families using scikit-learn and related estimators [16]. The logistic AdaBoost model used logistic regression as its base estimator. Top-k logistic regression used univariate F statistics to select k features within each training fold before fitting the logistic model. We screened candidate genes in the full discovery cohort, then assessed models by shuffled, stratified fivefold cross-validation (seed = 20260929). We ranked configurations by the mean area under the receiver operating characteristic curve (AUC) across discovery cross-validation and the two external cohorts. In a sensitivity analysis, we ranked configurations by discovery cross-validation AUC alone.

We selected a separate elastic net–penalized logistic regression model (l1_ratio = 0.9, C = 0.1) using the same three-cohort mean AUC criterion and fitted it to all discovery samples. We retained seven genes with nonzero coefficients. For each gene, we calculated its linear SHAP-style contribution by multiplying its fitted coefficient by the difference between the transformed expression value and the discovery-cohort mean [17]. The resulting contributions are in log-odds units. We report classification AUCs for the 41-feature support vector machine (SVM). The elastic net model provided the seven candidate genes and their feature contributions.

### Immune cell deconvolution

We estimated immune cell fractions in Python by linear ν-support vector regression with the LM22 signature matrix [18]. We converted log2 expression to the linear scale, applied quantile normalization and matched 517 LM22 genes. We compared ν values of 0.25, 0.5 and 0.75 using reconstruction error. To calculate deconvolution P values, we generated an empirical null distribution with 100 random draws from the mixture expression matrix. We retained samples with *P* < 0.05. We compared estimated cell fractions between groups with two-sided Mann–Whitney tests and applied Benjamini–Hochberg (BH) correction across 22 cell types. We used Spearman correlation to relate candidate gene expression to immune cell fractions and adjusted the P values across all 154 comparisons.

### Single-cell processing and expression analysis

We processed GSE179640 with Scanpy, Scrublet and Harmony [19–21]. We retained cells with 500–6,000 detected genes and a mitochondrial RNA percentage of 20% or less. Scrublet screened each sample separately using an expected doublet rate of 0.06. Genes detected in at least three cells were retained. For the atlas, we selected 3,000 highly variable genes, computed 50 principal components and applied Harmony at the sample level. We constructed a 20-nearest-neighbor graph from 40 components and applied Leiden clustering at a resolution of 0.6. We visualized the integrated atlas using uniform manifold approximation and projection (UMAP).

We reconstructed the expression matrix from the original counts for 101,018 cells and 27,423 features. Counts were normalized to 10,000 per cell and log1p transformed. We used these values without scaling for expression analyses. We checked major cell-type annotations against canonical markers. Stromal analysis used clustering at resolution 0.5 and reviewed state annotations. All seven candidates were excluded from the marker panels used for annotation. Within each tissue, we averaged expression by donor and major cell type for combinations represented by at least 20 cells. We ranked cell types by the median of their donor-level mean expression values, including only cell types represented by at least three eligible donors. We fitted the stromal UMAP to the Harmony-adjusted profiles of all 35,216 stromal cells using 40 components, 20 neighbors, a minimum distance of 0.35, Euclidean distance and seed 20261031. The plots display the seven retained states with their reviewed cluster labels.

### Donor-level comparisons and analysis of additional datasets

We combined samples from the same donor and tissue before analysis. Stromal comparisons required at least 20 cells per donor–tissue combination and at least four donors with paired tissues. We compared ectopic peritoneal lesions (EcP) with eutopic endometrium (EuE) from the same affected donors. We assessed differences in candidate gene expression and in predefined expression programs. Program scoring used 25 expression bins, 50 control genes per bin and seed 0. Dataset S8 in S1 File lists the program genes and scoring controls. In a sensitivity analysis, we excluded all seven candidates from both the signatures and the control sets. We used exact two-sided paired sign-flip tests and applied BH correction across the original family of 74 testable disease comparisons.

We analyzed GSE11691 and GSE37837 with donor-paired limma models [22]. We adjusted the six tests of three Reactome ECM programs across the two cohorts as one family. We also examined results for the seven candidates in GSE247695, the GSE213216 pilot, GSE214411 and GSE203191. Each dataset retained its original tissue contrast, effect scale and multiple-testing correction.

### Spatial transcriptomic analysis

We analyzed BEME-346 (source identifier BEME_346) and BEME-355G, the two GSE213216 Visium sections, separately. Whether the sections came from different donors could not be verified. Primary quality control retained tissue spots with at least 500 detected genes, at least 1,000 counts and a mitochondrial RNA percentage of 20% or less. The stricter sensitivity analysis required at least 1,000 genes, at least 2,000 counts and 15% or less mitochondrial RNA. We normalized counts to 10,000 per spot and applied the log1p transformation. We defined expression domains in each section using 2,000 variable genes and Leiden clustering at resolution 0.5. Domain labels were assigned separately for each section.

We calculated scores for ten predefined expression programs after excluding all seven candidate genes from the gene sets. Within each section, we fitted separate linear models to candidate expression and program scores using log1p total counts and mitochondrial RNA percentage as covariates. We calculated Spearman correlations between the residuals for each candidate and each program and reported these as descriptive, within-section associations. To assess spatial autocorrelation, we calculated Moran’s I on a nearest-neighbor lattice and used 999 permutations in right-tailed tests. We corrected across 28 tests defined by candidate, section and expression measure. Both sections were lesion tissue. The spatial gene sets are listed in Dataset S10 in S1 File.

### Molecular docking and local structural analysis

We used the experimentally determined structure of the MMP2 chain A fragment (PDB 8H78) [23] and docked BDE-183 with AutoDock Vina 1.2.7 using the Vina scoring function [24]. The grid center was (28.297, 24.706, −8.419) Å and its dimensions were (28.890, 34.682, 24.616) Å. Three runs with different seeds used an exhaustiveness of 32, 20 poses and an energy range of 5 kcal/mol. We selected the top-ranked pose from the seed with the median top-pose score. A residue contact was defined by a minimum heavy-atom distance of 4 Å or less.

We assessed local contact geometry by restrained energy minimization in OpenMM using the Amber14 protein force field, the TIP3P water model and OpenFF 2.3.0 ligand parameters [25]. We fixed the receptor heavy atoms, two Zn atoms and three Ca atoms. We applied a positional restraint of 1,000 kJ mol⁻¹ nm⁻² to the ligand heavy atoms and allowed the ligand, protein hydrogens and solvent to relax. The system had 1 nm of solvent padding and 0.15 M NaCl. Minimization was limited to 1,000 iterations. The anisotropic network model (ANM) comprised 168 Cα nodes and a node at the ligand centroid. We connected protein nodes within 15 Å and coupled the ligand node to residues with a minimum ligand–residue heavy-atom distance of 10 Å or less. The analysis used the modes with the 20 lowest positive eigenvalues [26]. The model represented the ligand as a single node and omitted explicit metal nodes.

### Statistical analysis

Group comparisons and donor-paired tests were two-sided. Tests of Moran’s I used right-tailed permutations. For each analysis, q denotes the BH-adjusted P value within the specified set of comparisons [27]. The exact paired tests assumed that donor differences were symmetric or exchangeable under the null.

### Ethical considerations

We downloaded the publicly available datasets used in this study from the Gene Expression Omnibus (GEO) between 27 May 2026 and 10 July 2026. All data had been deidentified before public release. The authors had no access to information that could identify individual participants during or after the study. We did not attempt to re-identify participants. We recruited no participants and collected no new specimens. We did not seek separate ethics approval because we considered it unnecessary for this secondary analysis of public, deidentified data.

## Results

### Chemical structure and predicted target collection

Fig 2A shows the structure of BDE-183. The four sources returned 97 unique genes from SwissTargetPrediction, 135 from TargetNet, 7 from CTD and 214 from PharmMapper. The combined list contained 375 distinct genes (Fig 2B and Fig S1A–B in S1 Appendix).

**Fig 2.**
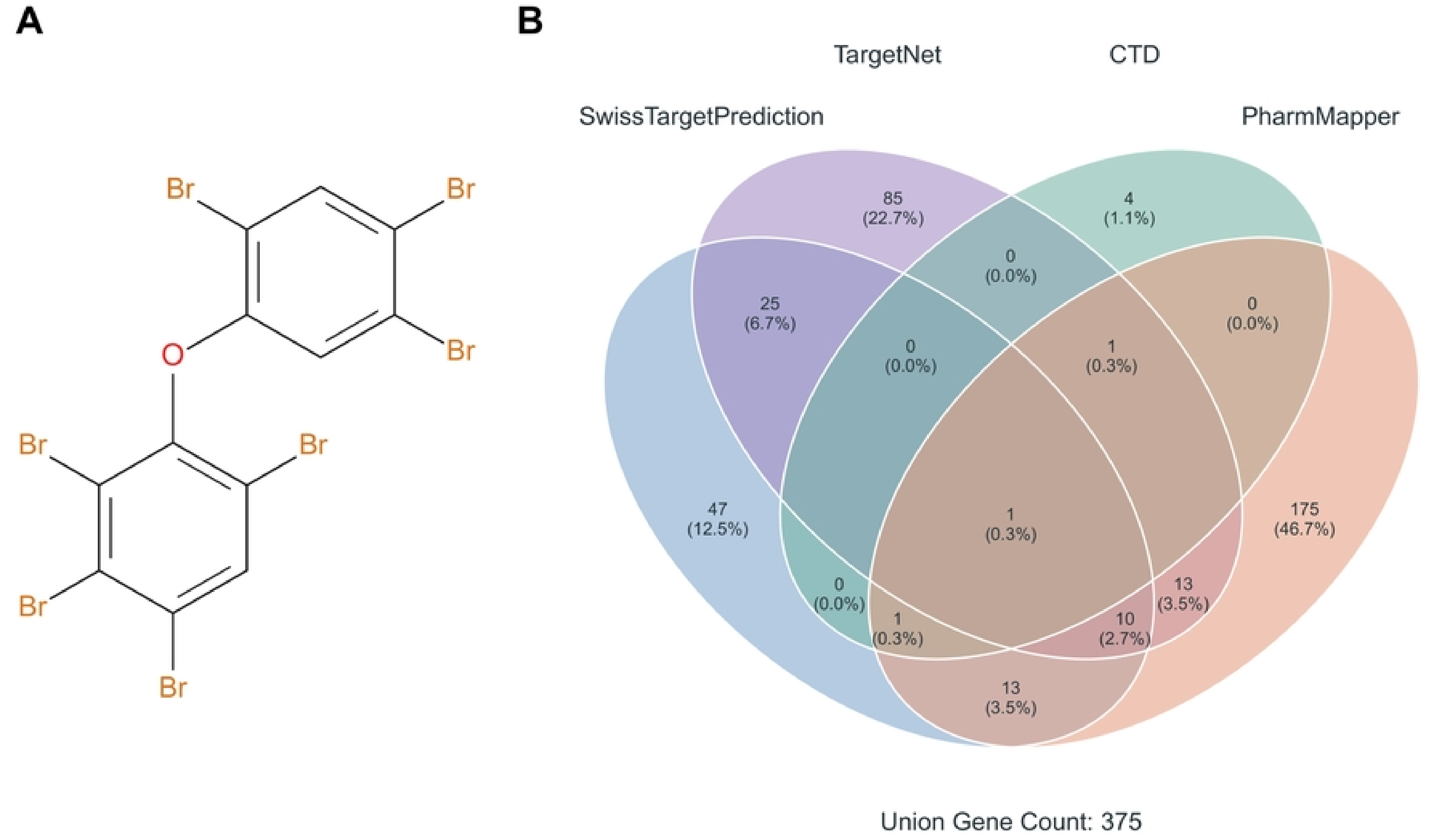
Chemical structure and target sources. A, chemical structure of BDE-183. B, overlap of the four target lists. Together the lists contain 375 distinct genes.

### Transcriptomic candidate screening and functional enrichment

Of the predicted targets, 360 were measurable in GSE51981. After probe aggregation, 9,682 of 21,726 genes met the differential expression criteria (Fig 3A–B). Coexpression analysis identified four modules and a gray group of unassigned genes. The module most positively correlated with disease status contained 3,051 genes (r = 0.465, *P* = 2.68 × 10⁻⁷), including 2,689 DEGs. The overlap between those DEGs and the BDE-183 target list yielded 42 candidates (Fig 3C–E). The soft-thresholding diagnostics and effect estimates for all 42 candidates are shown in Fig S2 in S1 Appendix.

**Fig 3.**
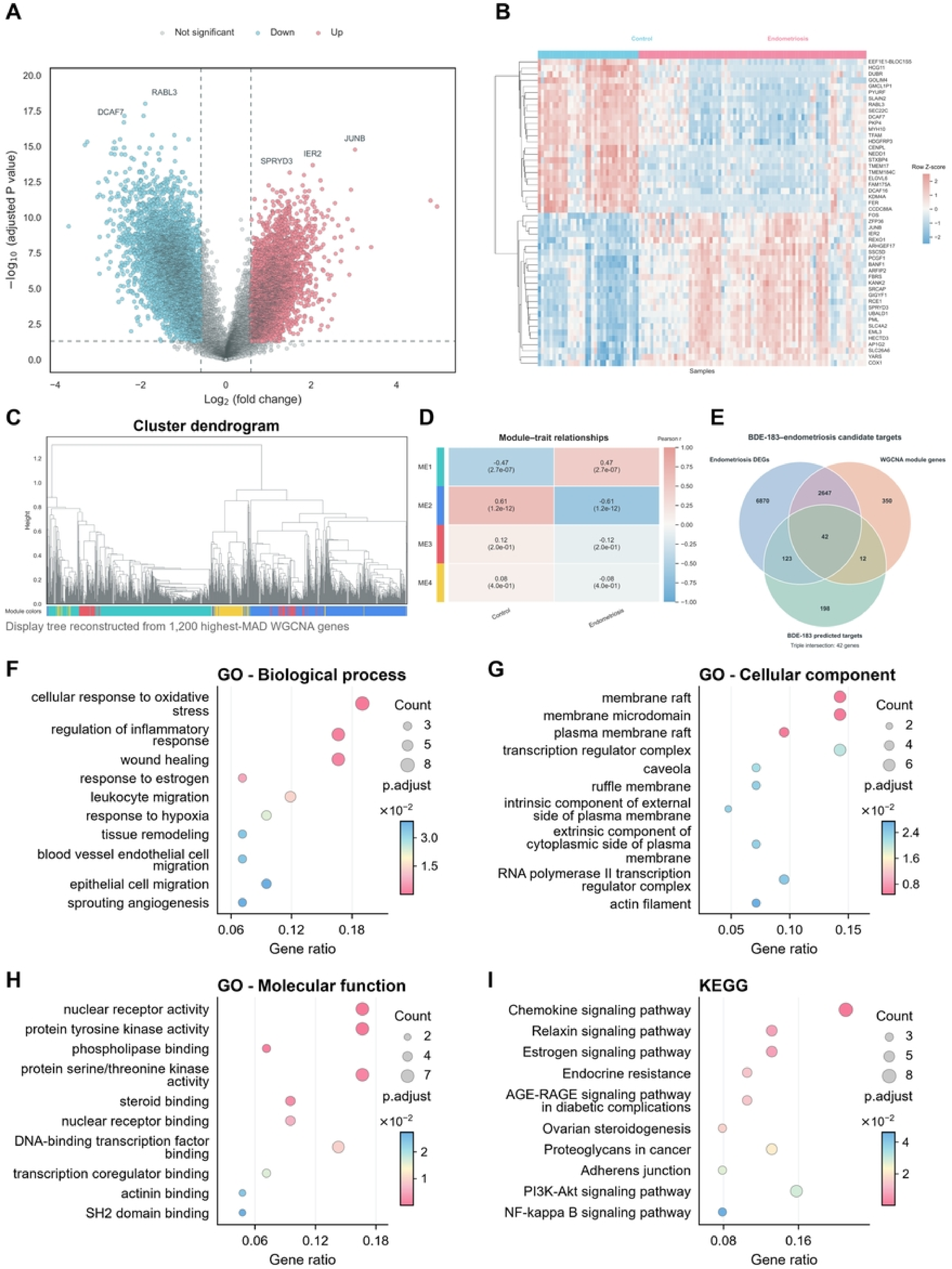
Transcriptomic candidate screening and annotation. A, differential expression in the discovery cohort. B, row Z scores for 25 upregulated and 25 downregulated genes selected by adjusted P value. C, dendrogram for the 1,200 genes with the highest median absolute deviation, shown with their original module assignments. D, Pearson correlations between module eigengenes and traits, with unadjusted P values in parentheses. E, overlap of the discovery DEGs, the selected coexpression module and the full 375-gene target list, yielding 42 candidates. F–I, selected terms from GO biological process, GO cellular component, GO molecular function and KEGG, respectively. Each panel shows ten terms selected by theme. The x-axis shows the gene ratio, dot size denotes the number of matched genes and color denotes the original adjusted P value. The color scale is specific to each panel.

The GO biological process terms selected for the 42 candidates included cellular responses to oxidative stress, regulation of inflammation, wound healing, migration and tissue remodeling (Fig 3F). The selected cellular component terms included membrane rafts and membrane microdomains (Fig 3G). Molecular function terms included nuclear receptor and kinase activities (Fig 3H). The selected KEGG pathways included chemokine, relaxin, estrogen and PI3K–Akt signaling pathways (Fig 3I). Dataset S2 in S1 File contains the 40 displayed terms, the original 1,057 records and the annotation review.

### Model-based candidate prioritization

The radial basis function SVM (C = 0.03) had the highest mean AUC across the three cohorts. With the candidate set fixed after screening the full discovery cohort, its fivefold cross-validation AUC was 0.914. AUCs in the two external cohorts used for model selection were 0.815 in GSE120103 and 0.917 in GSE25628 (Fig 4A). We also assessed external performance when model selection used only discovery cross-validation (Fig S4B in S1 Appendix).

**Fig 4.**
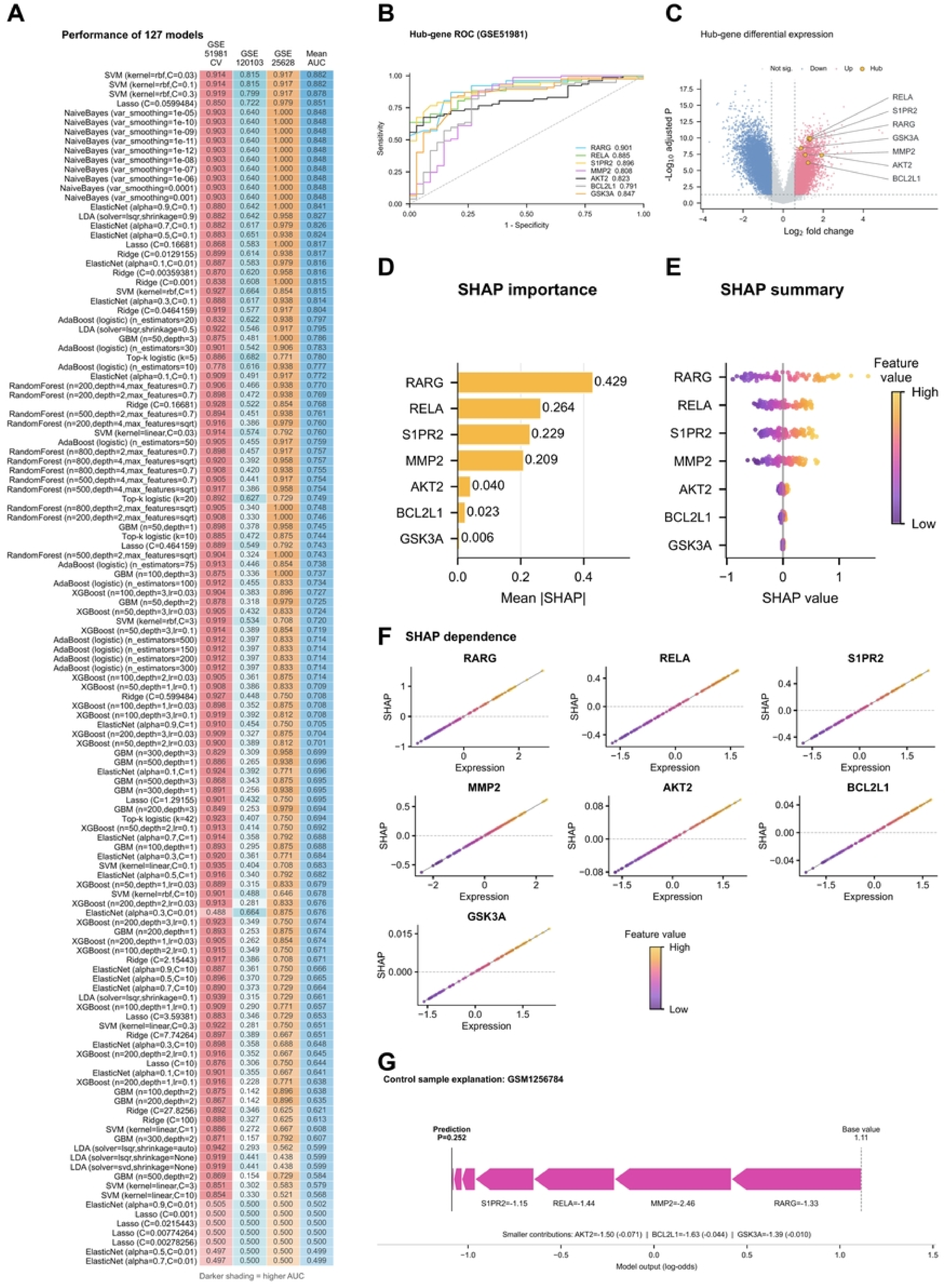
Model comparison and sparse model interpretation. A, comparison of 127 classifier configurations, ranked by the unrounded mean AUC across three cohorts. Logistic AdaBoost uses logistic regression as its base estimator. Top-k logistic regression uses univariate feature selection before fitting the logistic model. B, single-gene ROC curves showing apparent discrimination in GSE51981. C, differential expression. D–F, mean absolute SHAP-style contributions, their distributions and their relationships with expression in the elastic net model. G, a force plot of feature contributions for one control sample. The AUCs for the selected model refer to the 41-feature SVM. The candidate genes and feature contributions were derived from the elastic net model.

The separate elastic net model retained *RARG*, *RELA*, *S1PR2*, *MMP2*, *AKT2*, *BCL2L1* and *GSK3A* (Fig S4D in S1 Appendix). In the discovery cohort, we assessed case–control discrimination using single-gene receiver operating characteristic (ROC) curves and tested for differential expression (Fig 4B–C). In the bulk discovery cohort, *MMP2* expression was higher in endometriosis (log2 fold change = 1.101, adjusted *P* = 3.95 × 10⁻⁸, Fig 4C). *RARG*, *RELA* and *S1PR2* had the largest mean absolute SHAP-style contributions. *MMP2* had an elastic net coefficient of 0.256 and ranked fourth by mean absolute SHAP-style contribution (0.209 log-odds units, Fig 4D). Contributions increased with standardized expression for all seven genes (Fig 4E–F). *RARG* and *MMP2* made the largest negative contributions to the log-odds in the control sample shown (Fig 4G). We carried all seven genes forward to the single-cell and spatial analyses.

### Immune cell composition and associations with candidate gene expression

LM22-based deconvolution retained 64 of 111 samples, including 55 from individuals with endometriosis and 9 controls (Fig S5A in S1 Appendix). Estimated immune cell composition varied across these samples (Fig 5A). Five of the 22 cell fractions differed between groups at *q* < 0.05 (Fig S5B in S1 Appendix). The endometriosis group had higher estimated fractions of follicular helper T cells and regulatory T cells and lower fractions of M1 macrophages and activated dendritic cells. The distributions of γδ T cells also differed, although the median estimated fraction was zero in both groups (Fig 5B).

**Fig 5.**
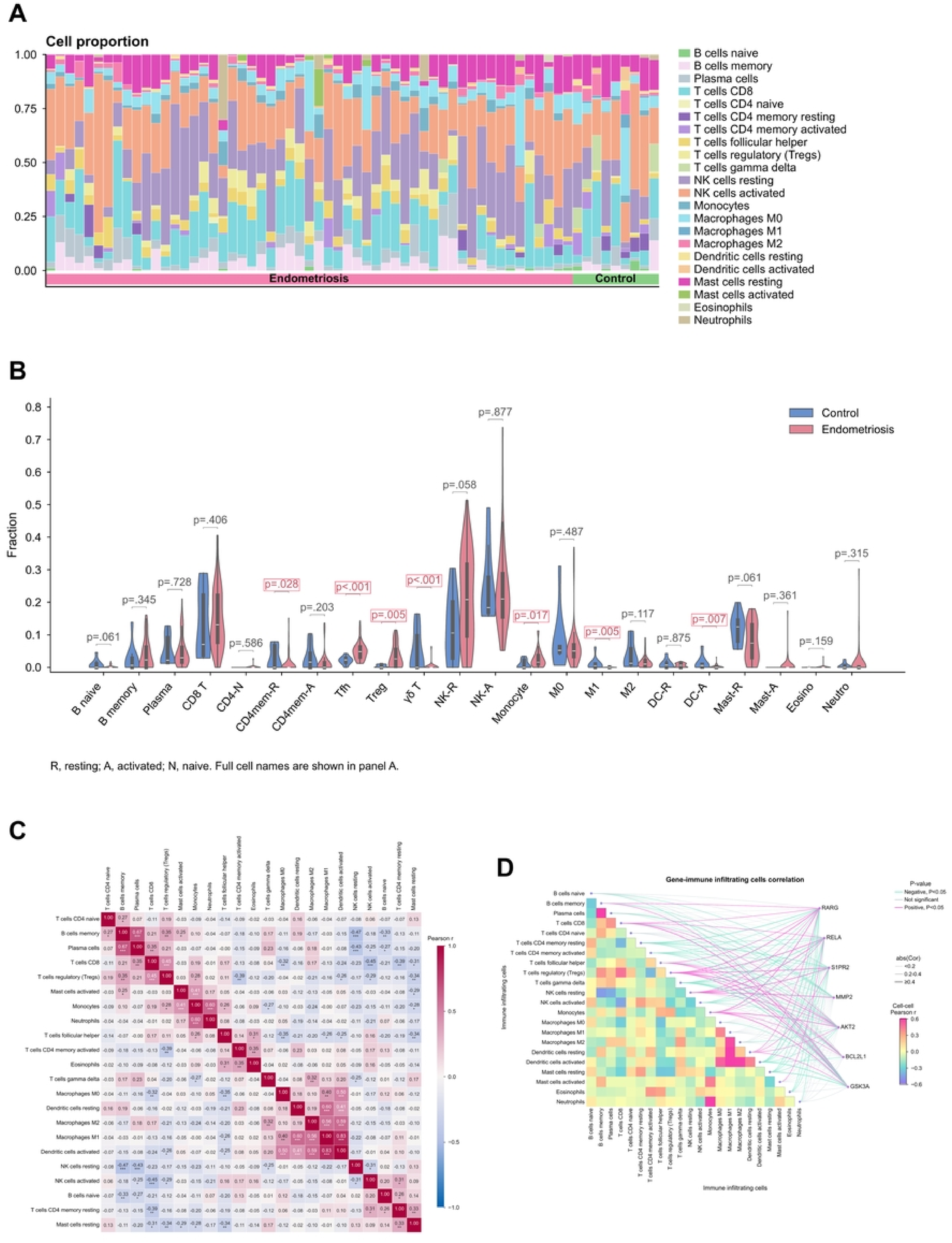
Estimated immune cell fractions and associations with candidate gene expression. A, estimated relative immune cell fractions for the 64 samples retained by LM22-based deconvolution. B, distributions of cell fractions by group with two-sided Mann–Whitney P values. C, Pearson correlations between estimated fractions. For distinct cell types, *, ** and *** denote unadjusted two-sided *P* < 0.05, *P* < 0.01 and *P* < 0.001, respectively. D, Spearman correlations between candidate gene expression and estimated immune cell fractions. Edge colors indicate the direction and whether *P* < 0.05. Edge width represents the absolute correlation. Panels B and D show unadjusted P values. Adjusted results for all 22 group comparisons and 154 gene–cell fraction correlations are shown in Fig S5B–C in S1 Appendix.

Among the estimated cell fractions in the 64 retained samples, M1 macrophages and activated dendritic cells had the strongest positive correlation (Pearson r = 0.83, Fig 5C). Of 154 associations between the seven candidates and 22 estimated immune cell fractions, 57 met the false discovery rate (FDR) criterion (Fig 5D and Fig S5C in S1 Appendix). *MMP2* expression correlated positively with the estimated fraction of resting natural killer (NK) cells (Spearman ρ = 0.483, *q* = 0.000755) and negatively with the estimated plasma cell fraction (ρ = −0.471, *q* = 0.00102).

### Single-cell atlas and candidate localization

After filtering and doublet removal, the atlas included 101,018 cells from 31 samples and 14 donors, with 27,423 retained features (Fig 6A and Fig S6A–B in S1 Appendix). *DCN* and *LUM* marked fibroblasts, and *EPCAM* and *WFDC2* marked epithelial cells (Fig 6B). When cells were pooled by group, fibroblasts accounted for a larger fraction of cells from the endometriosis group. Epithelial cells accounted for a larger fraction of cells from the control group (Fig 6C,E).

**Fig 6.**
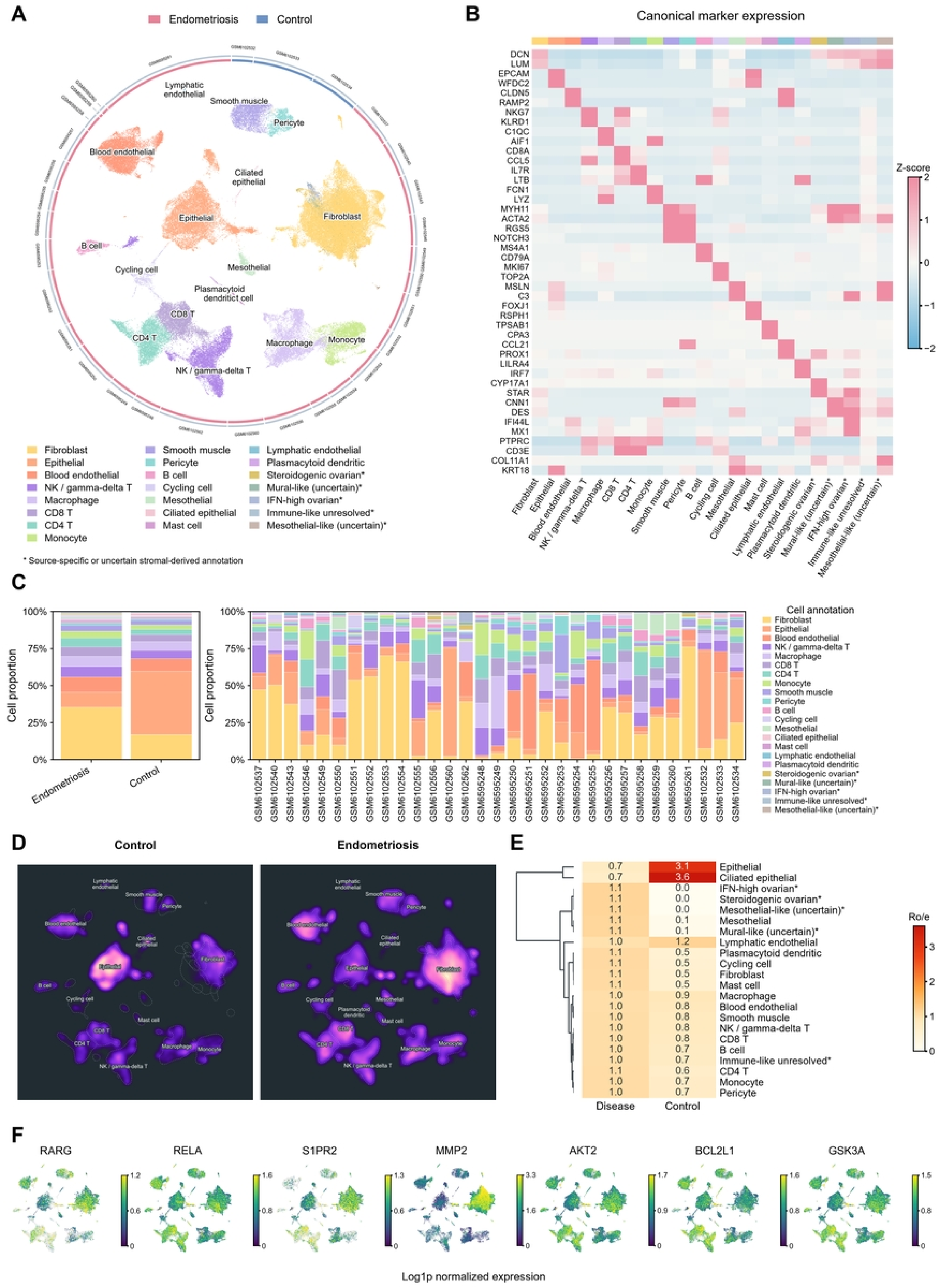
Single-cell atlas and cellular localization of candidate genes. A, UMAP of the integrated atlas, colored by annotated cell type. The outer rings indicate sample and group. B, mean log1p expression of canonical markers by cell type, standardized using the mean and standard deviation across all cells for each gene. C, cell composition by group and sample. D, cell density by group on shared UMAP coordinates. Each map is scaled to its group maximum, with contours based on all cells. E, observed-to-expected ratios of cell counts (Ro/e) by group and cell type. In panel E, Disease denotes Endometriosis. F, UMAP expression maps for the seven candidates, based on unscaled log1p values from the original counts. Each color scale is capped at the 99.5th percentile of expression across all cells for that gene. The atlas contains 101,018 cells from 31 samples and 14 donors. The 22 annotated cell types include source-specific or uncertain stromal-like groups. The cell fractions and Ro/e describe the sampled cells. The marker review and estimates of expression by donor and cell type are shown in Fig S7A,C in S1 Appendix. The group composition panels pool EuE, EcP, EcPA and EcO in the endometriosis group and compare them with Ctrl samples.

Among the major cell types evaluated in peritoneal lesions, fibroblasts had the highest *MMP2* expression when ranked by the median of donor means (2.224 across eight donors, Fig 6F and Fig S7C in S1 Appendix). Fibroblasts also ranked highest for *RARG*, *S1PR2* and *AKT2* (Fig S7C in S1 Appendix). We then compared the candidates within the stromal compartment.

### Stromal cell states and donor-paired analyses

Review of the initial 35,216 stromal cells identified 12 expression states (Fig S7B in S1 Appendix). The main analysis included 33,528 cells across seven states, among them a remodeling state marked by *MMP10* (Fig 7A–B). The remaining 1,688 cells belonged to steroidogenic, IFN-high ovarian, mural-like, immune-like or mesothelial-like states. The proportions of the retained states varied by sample and between the pooled endometriosis and control groups (Fig 7C–D). *MMP2* expression was detected in several states, including the TCF21-CFH+ ovarian-enriched state (Fig 7E).

**Fig 7.**
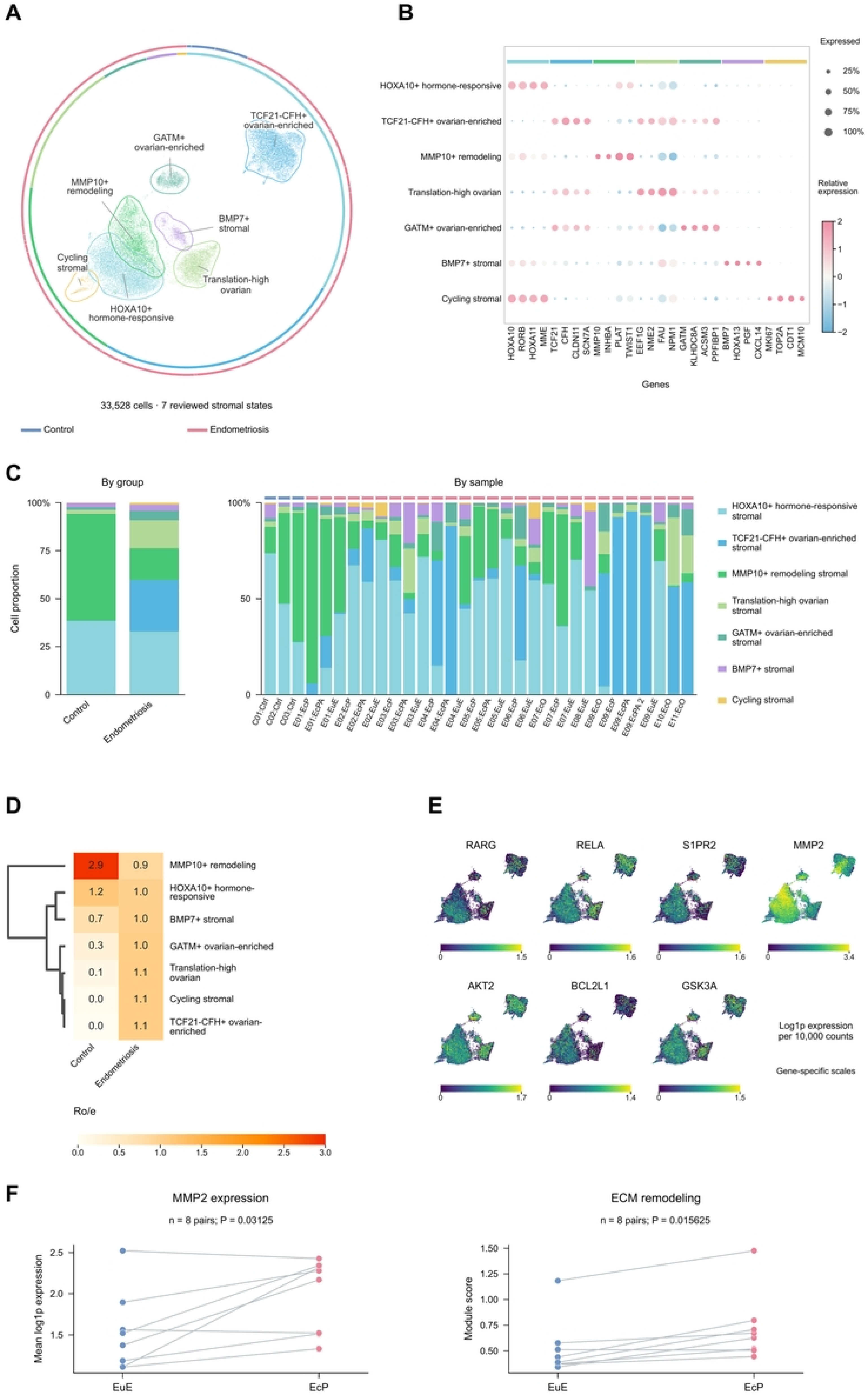
Stromal cell states and donor-paired remodeling features. A, UMAP of seven retained stromal states based on Harmony-adjusted profiles. The rings show composition by sample, group and state. B, marker gene expression by state. Dot size shows the percentage of cells with detectable expression, and color shows relative expression. C, proportions of stromal states by group and sample. D, descriptive observed-to-expected ratios of cell counts (Ro/e). E, expression maps for the seven candidates, with each color scale capped at the 99th percentile among cells expressing that gene. F, paired comparison of *MMP2* expression and ECM remodeling scores between peritoneal lesions (EcP) and eutopic endometrium (EuE) from eight affected donors. Each line connects the two tissues from one donor. P values in panel F are from exact two-sided paired sign-flip tests. The atlas review identified 12 states among 35,216 stromal cells. The analysis retained 33,528 cells in seven states and excluded 1,688 cells in five source-specific or uncertain states. *MMP10* and accompanying markers defined the remodeling state. S7–S8 Figs show the full set of states, scores and donor comparisons. For composition and Ro/e, the endometriosis group pools EuE, EcP, EcPA and EcO, and the control group uses Ctrl.

We compared all seven candidates across donors and tissue contexts (Fig S8B in S1 Appendix). In the paired analysis, mean log-normalized *MMP2* expression was 0.452 higher in peritoneal lesions than in eutopic endometrium, with a positive difference in six of eight donors. The stromal ECM score, which includes *MMP2*, was 0.195 higher in lesions (Fig 7F). The difference remained positive when the seven candidates were excluded (Fig S8A in S1 Appendix). Multiple-testing results are reported in Table 2 and Fig S8A in S1 Appendix.

**Table 2.** Summary of multilevel analyses of MMP2.

| **Evidence** | ***MMP2* result** | **Interpretation** |
|---|---|---|
| Discovery-cohort bulk transcriptomes | log2FC 1.101 adjusted P 3.95 × 10<sup>−8</sup> | Discovery-tissue upregulation (Fig 4C) |
| Paired lesion–eutopic stroma | Mean paired difference = 0.452 (*P* = 0.03125, *q* = 0.23125) | Positive paired estimate (Fig 7F) |
| GSE247695 stroma | log2FC 0.876 q 0.400 | Positive estimate (Fig S8B in S1 Appendix and Dataset S8 in S1 File) |
| GSE213216 pilot stroma | log2FC 0.192 q 0.919 | Positive estimate (Fig S8B in S1 Appendix and Dataset S8 in S1 File) |
| Paired bulk | q 0.469 and 0.667 | Positive effects in both cohorts; *q*>0.05 (Fig S3A in S1 Appendix) |
| Spatial residual correlation (Spearman ρ) | 0.448 and 0.240 | Positive within-lesion association (Fig 8K–L) |
| Docking pose | Vina score −6.49 kcal/mol; 8 contacts within 4 Å | Predicted binding arrangement (Fig 9A) |
| Restrained energy minimization | 8 initial contacts retained; 9 after minimization | Contact geometry under fixed-framework and ligand restraints (Fig 9B) |

For the paired stromal comparison, we subtracted log-normalized MMP2 expression in the eutopic endometrium from that in the peritoneal lesion for each donor.

### Spatial comparison and prioritization of MMP2

Clustering identified six spatial expression domains in BEME-346 and eight in BEME-355G (Fig 8A–D). After primary quality control, 1,169 spots remained in BEME-346 and 1,352 in BEME-355G. *MMP2* was detected in 82.55% and 84.47% of retained spots, respectively (Fig 8E–F, Fig S9A,C in S1 Appendix and Dataset S9 in S1 File). We calculated the spatial ECM score from a gene set that excluded all seven candidates. After adjustment for sequencing depth and mitochondrial RNA percentage, *MMP2* had the strongest Spearman correlation with that score among the candidates in both sections (ρ = 0.448 and 0.240, Fig 8K–L and Fig S10A–B in S1 Appendix).

**Fig 8.**
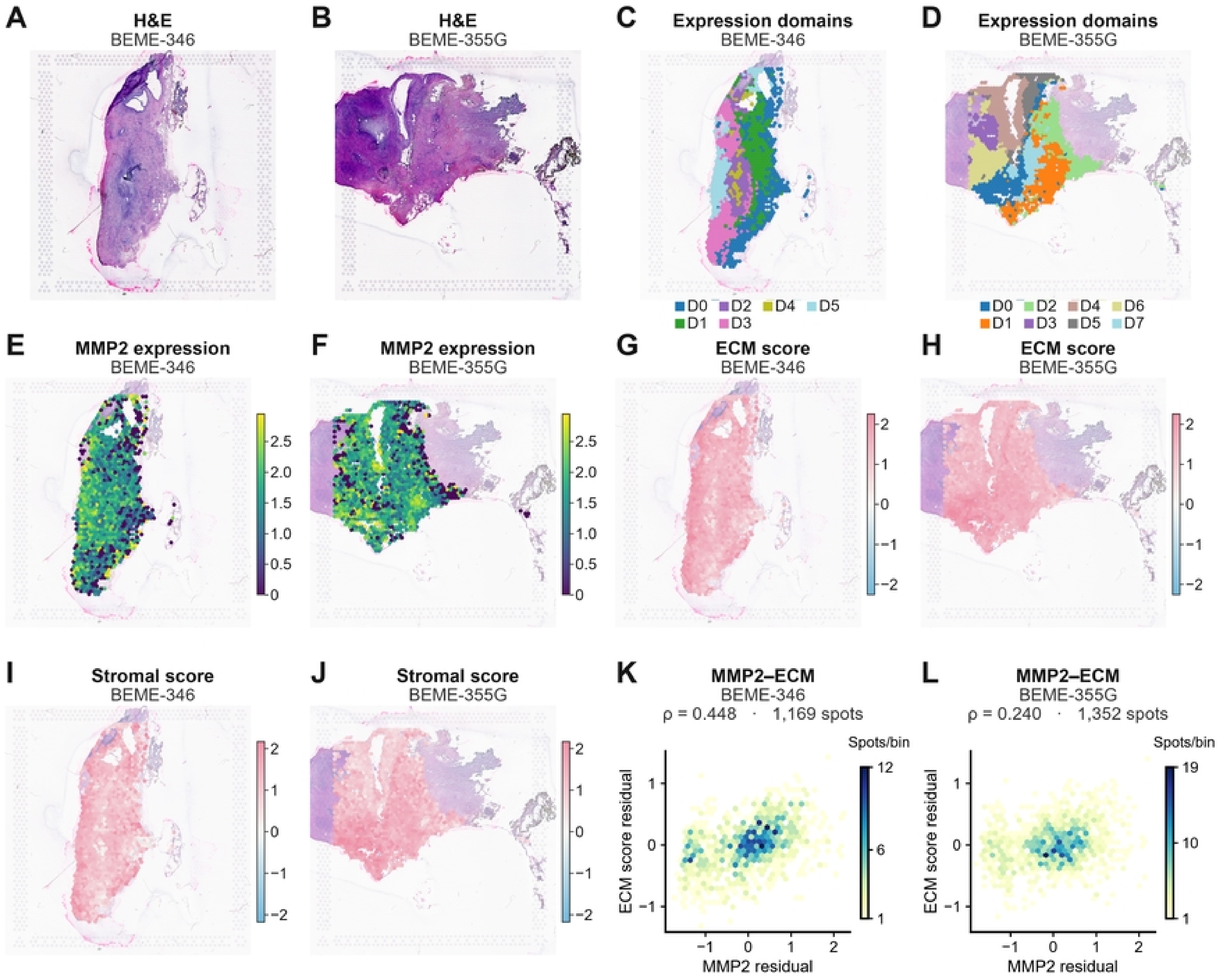
Spatial expression of MMP2 and association with ECM scores in two lesion sections. The two lesion sections are BEME-346 (section 1) and BEME-355G (section 2). A–B, hematoxylin and eosin (H&E) staining. C–D, expression domains identified separately in each section. E–F, maps of *MMP2* expression after normalizing total counts to 10,000 per spot and applying a log1p transformation. G–H, ECM scores. I–J, stromal scores. K–L, hexbin plots relating *MMP2* expression to ECM scores after adjustment for sequencing depth and mitochondrial RNA percentage. The axes show residuals from the two adjustment models. Color denotes the number of spots per bin. Each Spearman correlation uses all retained spots in the corresponding section.

*MMP2* expression residuals were spatially autocorrelated in both sections. Moran’s I was 0.184 in BEME-346 and 0.133 in BEME-355G (permutation *P* = 0.001 and *q* = 0.0056 across 28 tests, Fig S9D in S1 Appendix and Dataset S10 in S1 File). The *MMP2*–ECM correlation was measured across spatial spots, each of which can contain multiple cells. The gene sets for the ECM and stromal scores shared six genes (Fig 8G–J and Dataset S10 in S1 File).

We selected MMP2 for docking after comparing all seven candidates in the single-cell and spatial data. MMP2 expression ranked highest in fibroblasts among the major cell types examined in peritoneal lesions (Fig S7C in S1 Appendix). Among the seven candidates, MMP2 showed the strongest correlation with the ECM score in both lesion sections (Fig 8K–L).

### Docking poses and local structural analysis

The representative docking pose for BDE-183 in MMP2 had a Vina score of −6.49 kcal/mol. Eight MMP2 residues were within 4 Å of the ligand (Fig 9A). Fig S11A in S1 Appendix shows the pose scores from all three docking runs.

**Fig 9.**
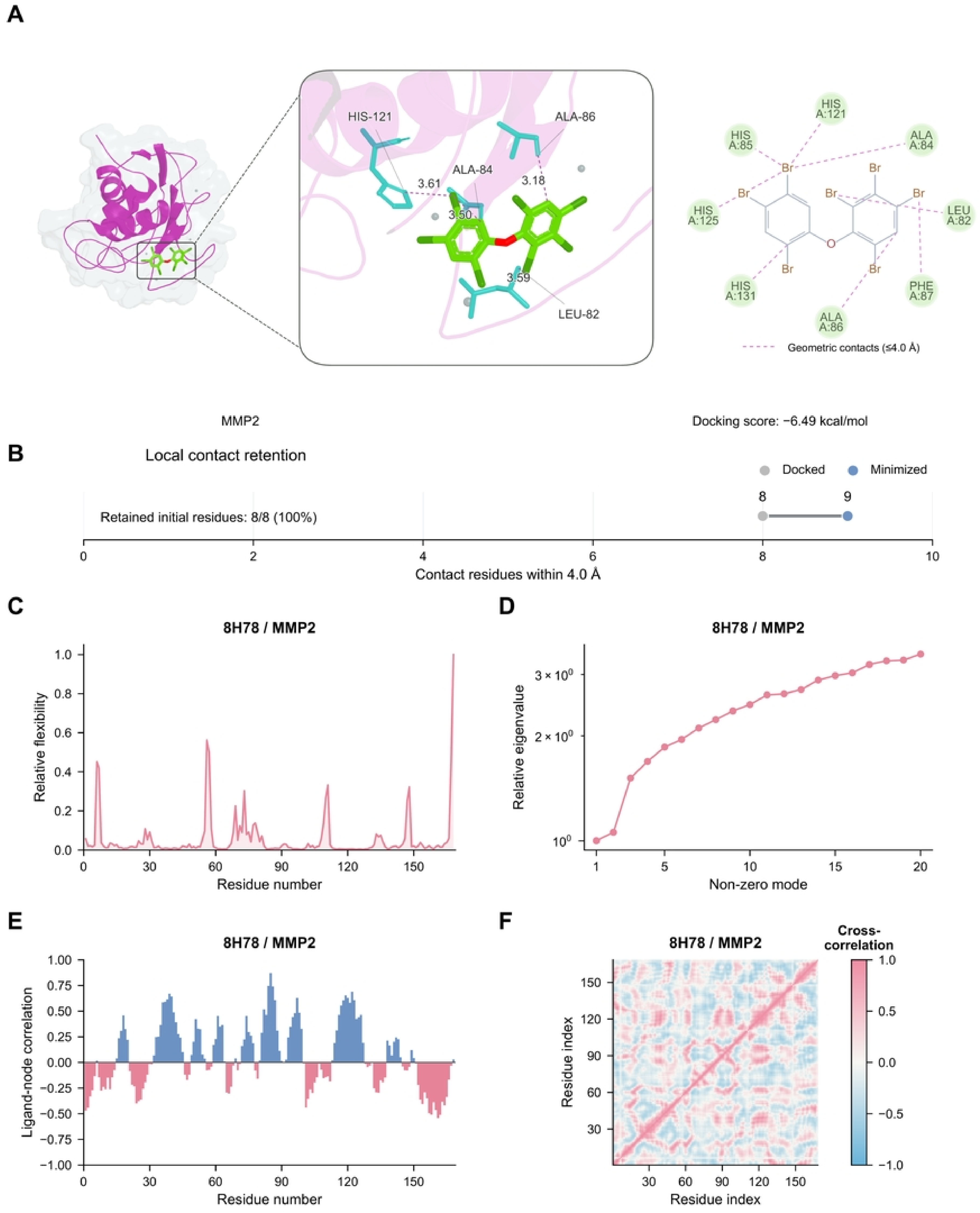
MMP2 docking and local structural analysis. A, representative predicted docking pose for BDE-183 in MMP2, with a close-up of the pocket and residue contacts. The Vina score was −6.49 kcal/mol. B, the number of residues within 4 Å of the ligand increased from eight to nine after restrained energy minimization. All eight initial contacts were retained. Distances are minimum heavy-atom distances. Receptor heavy atoms, two Zn atoms and three Ca atoms were fixed, and ligand heavy atoms had positional restraints. C–F, ANM estimates of relative flexibility, relative eigenvalues, ligand-centroid–residue modal correlation and residue–residue cross-correlation. Fig S11 in S1 Appendix shows the pose scores, metal-site distances and docking settings. Fig S12 in S1 Appendix shows residue distances, minimization settings and forces, the ANM eigenvalue spectrum and the network adjacency matrix.

We minimized the energy of the docked complex with the receptor heavy atoms and all five metal atoms fixed and with positional restraints on the ligand heavy atoms. The minimized pose retained all eight initial residue contacts and gained one contact within 4 Å (Fig 9B). The coarse-grained ANM estimated relative flexibility, relative eigenvalues and modal correlations under the harmonic approximation (Fig 9C–F). Residue distances, minimization diagnostics and network properties are shown in Fig S12A–F in S1 Appendix.

## Discussion

Fibroblasts had the highest *MMP2* expression among the major cell types examined in peritoneal lesions (Fig 6F and Fig S7C in S1 Appendix). At the tissue level, spots with higher *MMP2* expression tended to have higher ECM scores within each lesion section after adjustment for sequencing depth and mitochondrial RNA percentage (Fig 8K–L and Fig S10A–B in S1 Appendix).

Higher adipose BDE-183 concentrations were associated with deep infiltrating endometriosis in a case–control study [2]. In the ENDO Study, the overall adjusted association for PBDE-183 did not reach statistical significance. The estimate was positive in a sensitivity analysis restricted to women with a surgically normal pelvis as the reference group [28]. A subsequent analysis of six other PBDE congeners in the ENDO cohort found no significant associations between their adipose-to-serum ratios and endometriosis [29]. The studies used different exposure measures and reference groups. Endocrine activity also varies across brominated flame-retardant congeners [30].

Membrane-type matrix metalloproteinases and TIMP2 participate in the activation of pro-MMP2 at the cell surface [31]. MMP2 transcript levels, proenzyme abundance and extracellular enzyme activity therefore reflect distinct levels of MMP2 regulation. In endometriosis models, doxycycline treatment was associated with reduced MMP2 activity and invasion in 12Z epithelial cells and with reduced gelatinase activity in primary stromal cultures [32].

The elastic net model retained RELA among the seven candidates (Fig 4D and Fig S4D in S1 Appendix). MMP2 expression correlated positively with estimated resting NK cell fractions and negatively with plasma cell fractions (Fig S5C in S1 Appendix). Endometriotic epithelial cells can induce MMP expression in stromal cells through NF-κB signaling [3]. EMMPRIN (CD147) can increase MMP2 transcription and secretion in human uterine fibroblasts [33]. In another endometrial cell model, disrupting CD147 reduced cell migration and survival without a detectable change in MMP2 expression or gelatinase activity [34].

Substrate stiffness can affect proliferation and fibrotic phenotypes in stromal cells from deep endometriotic lesions [35]. In three-dimensional spheroids, migration and matrix remodeling vary between type I collagen and Matrigel. Stromal and epithelial models also differ in their responses to MMP inhibition [36]. The composition and stiffness of the lesion matrix may therefore influence the expression of remodeling genes.

We detected *MMP2* expression in fibroblasts in the single-cell atlas (Fig 6F). Prior single-cell studies have described tissue-specific cell populations in endometriosis [5,6], including diverse cell populations in fibrotic and vascular compartments [37]. Comparisons of primary stromal cultures with eutopic endometrium from affected individuals have also identified functional differences by lesion type [38]. Of the seven stromal states analyzed here, we identified the remodeling state by *MMP10* and accompanying markers (Fig 7A–B and Fig S7A–B in S1 Appendix).

*MMP2* effect estimates were positive across all three stromal comparisons of lesions with eutopic endometrium (Table 2). Averaging expression by donor accounts for the dependence among cells sampled from the same individual [39,40].

A spatial spot can capture multiple cells. The correlation between *MMP2* expression and ECM scores may reflect differences in the cell types present, variation in expression within a cell type, or both. The gene sets for the ECM and stromal scores share six genes (Dataset S10 in S1 File). Estimating cell-type abundance with a method such as cell2location could help determine how much of the spatial correlation reflects cell composition [41].

AUCs from both external cohorts contributed to SVM selection (Fig 4A). An independent assessment of the selected model would require a separate cohort [42].

The 8H78 crystal structure contains MMP2 bound to a selective inhibitor that has been characterized biochemically and kinetically [23]. In the predicted BDE-183 pose, eight MMP2 residues were within 4 Å of the ligand (Fig 9A). Redocking the crystallographic ligand yielded a pose close to its experimental conformation. The highest-ranked pose reproduced the conformation less closely. Fig S11A–C in S1 Appendix shows the BDE-183 docking scores, metal-site distances and search settings. At metal-containing sites, the scoring function and the treatment of metal coordination influence the predicted geometry [43]. Restrained minimization assessed the contacts around the predicted pose (Fig 9B). The ANM estimated relative flexibility and correlated motions under the harmonic approximation (Fig 9C–F and Fig S12A–F in S1 Appendix).

PharmMapper identified MMP2 as a candidate target of BDE-183 (Dataset S1 in S1 File). The available transcriptomic cohorts lacked measurements of BDE-183 exposure, leaving the exposure–expression association untested.

A follow-up study could expose patient-derived stromal cells to a range of BDE-183 concentrations for different durations, using vehicle controls and monitoring cell viability. MMP2 expression, enzyme activity and ECM turnover would provide complementary readouts. MMP2 depletion and rescue would test whether it contributes to the cellular response. Purified-enzyme assays and measurements of target engagement could assess direct effects. Matrix composition and stiffness should be controlled [35,36]. Replication across donors should use comparable lesion sites and document menstrual phase and treatment history.

## Conclusion

Among the predicted BDE-183 targets, MMP2 was prioritized because of its expression in lesion fibroblasts and its spatial association with ECM remodeling scores. Whether BDE-183 exposure alters MMP2 activity and ECM turnover in endometriotic stromal cells remains an open question.

## Data Availability

The transcriptomic datasets are publicly available from the NCBI Gene Expression Omnibus (https://www.ncbi.nlm.nih.gov/geo/) under accession numbers GSE51981, GSE120103, GSE25628, GSE179640, GSE11691, GSE37837, GSE213216, GSE247695, GSE214411, GSE203191. The protein structure is available from the RCSB Protein Data Bank (https://www.rcsb.org/structure/8H78). Datasets S1–S12 in S1 File contain target lists, enrichment results, cohort comparisons, processed outputs and analysis parameters. S1 Appendix provides an index of the files for each analysis.

https://www.ncbi.nlm.nih.gov/geo/query/acc.cgi?acc=GSE203191

https://www.ncbi.nlm.nih.gov/geo/query/acc.cgi?acc=GSE214411

https://www.ncbi.nlm.nih.gov/geo/query/acc.cgi?acc=GSE247695

https://www.ncbi.nlm.nih.gov/geo/query/acc.cgi?acc=GSE213216

https://www.ncbi.nlm.nih.gov/geo/query/acc.cgi?acc=GSE37837

https://www.ncbi.nlm.nih.gov/geo/query/acc.cgi?acc=GSE11691

https://www.ncbi.nlm.nih.gov/geo/query/acc.cgi?acc=GSE179640

https://www.ncbi.nlm.nih.gov/geo/query/acc.cgi?acc=GSE25628

https://www.ncbi.nlm.nih.gov/geo/query/acc.cgi?acc=GSE120103

## Competing interests

The authors declare no competing interests.

## Data availability

Public transcriptomic datasets are available from the NCBI Gene Expression Omnibus using the accession numbers in Table 1 [44–53]. Datasets S1–S12 in S1 File contain target lists, enrichment results, cohort comparisons and processed outputs and parameters for the modeling, immune, single-cell, spatial and structural analyses. The data index (S1 Appendix) identifies the files for each analysis.

## Supporting information

**S1 Appendix. Supporting figures and data index.** Figures S1–S12 appear on pages 1–12. Pages 13–16 list the contents of S1 File and summarize additional cohort and tissue comparisons. (PDF)

**S1 File. Data and analysis outputs.** Datasets S1–S12 cover target screening, enrichment, modeling, immune profiles, single-cell and spatial analyses, and structural analyses. Extract the archive to access 14 ZIP files. Dataset S7 is split into three parts. (ZIP)

## Notes

### Competing Interest Statement

The authors have declared no competing interest.

### Author Declarations

This study involved the secondary analysis of publicly available, deidentified transcriptomic datasets obtained from the NCBI Gene Expression Omnibus (GEO). No new human participants were recruited, and no human specimens or tissues were collected for this study.

## References

1. Zondervan KT, Becker CM, Missmer SA. Endometriosis. N Engl J Med. 2020;382:1244–1256. doi: 10.1056/NEJMra1810764

2. Ploteau S, Cano-Sancho G, Volteau C, Legrand A, Vénisseau A, Vacher V, et al. Associations between internal exposure levels of persistent organic pollutants in adipose tissue and deep infiltrating endometriosis with or without concurrent ovarian endometrioma. Environ Int. 2017;108:195–203. doi: 10.1016/j.envint.2017.08.019

3. Zhang H, Li M, Wang F, Liu S, Li J, Wen Z, et al. Endometriotic epithelial cells induce MMPs expression in endometrial stromal cells via an NFkappaB-dependent pathway. Gynecol Endocrinol. 2010;26:456–467. doi: 10.3109/09513590903366988

4. Zhang Q, Duan J, Liu X, Guo SW. Platelets drive smooth muscle metaplasia and fibrogenesis in endometriosis through epithelial-mesenchymal transition and fibroblast-to-myofibroblast transdifferentiation. Mol Cell Endocrinol. 2016;428:1–16. doi: 10.1016/j.mce.2016.03.015

5. Tan Y, Flynn WF, Sivajothi S, Luo D, Bozal SB, Davé M, et al. Single-cell analysis of endometriosis reveals a coordinated transcriptional programme driving immunotolerance and angiogenesis across eutopic and ectopic tissues. Nat Cell Biol. 2022;24:1306–1318. doi: 10.1038/s41556-022-00961-5

6. Fonseca MAS, Haro M, Wright KN, Lin X, Abbasi F, Sun J, et al. Single-cell transcriptomic analysis of endometriosis. Nat Genet. 2023;55:255–267. doi: 10.1038/s41588-022-01254-1

7. Edgar R, Domrachev M, Lash AE. Gene Expression Omnibus: NCBI gene expression and hybridization array data repository. Nucleic Acids Res. 2002;30:207–210. doi: 10.1093/nar/30.1.207

8. Tamaresis JS, Irwin JC, Goldfien GA, Rabban JT, Burney RO, Nezhat C, et al. Molecular classification of endometriosis and disease stage using high-dimensional genomic data. Endocrinology. 2014;155:4986–4999. doi: 10.1210/en.2014-1490

9. Daina A, Michielin O, Zoete V. SwissTargetPrediction: updated data and new features for efficient prediction of protein targets of small molecules. Nucleic Acids Res. 2019;47:W357–W364. doi: 10.1093/nar/gkz382

10. Yao ZJ, Dong J, Che YJ, Zhu MF, Wen M, Wang NN, et al. TargetNet: a web service for predicting potential drug-target interaction profiling via multi-target SAR models. J Comput Aided Mol Des. 2016;30:413–424. doi: 10.1007/s10822-016-9915-2

11. Wang X, Shen Y, Wang S, Li S, Zhang W, Liu X, et al. PharmMapper 2017 update: a web server for potential drug target identification with a comprehensive target pharmacophore database. Nucleic Acids Res. 2017;45:W356–W360. doi: 10.1093/nar/gkx374

12. Davis AP, Grondin CJ, Johnson RJ, Sciaky D, McMorran R, Wiegers J, et al. The Comparative Toxicogenomics Database: update 2019. Nucleic Acids Res. 2019;47:D948–D954. doi: 10.1093/nar/gky868

13. Langfelder P, Horvath S. WGCNA: an R package for weighted correlation network analysis. BMC Bioinformatics. 2008;9:559. doi: 10.1186/1471-2105-9-559

14. Ashburner M, Ball CA, Blake JA, Botstein D, Butler H, Cherry JM, et al. Gene ontology: tool for the unification of biology. Nat Genet. 2000;25:25–29. doi: 10.1038/75556

15. Kanehisa M, Goto S. KEGG: Kyoto Encyclopedia of Genes and Genomes. Nucleic Acids Res. 2000;28:27–30. doi: 10.1093/nar/28.1.27

16. Pedregosa F, Varoquaux G, Gramfort A, Michel V, Thirion B, Grisel O, et al. Scikit-learn: machine learning in Python. J Mach Learn Res. 2011;12:2825–2830. Available from: https://www.jmlr.org/papers/v12/pedregosa11a.html

17. Lundberg SM, Lee SI. A unified approach to interpreting model predictions. Advances in Neural Information Processing Systems. 2017;30. Available from: https://proceedings.neurips.cc/paper_files/paper/2017/hash/8a20a8621978632d76c43dfd28b67767-Abstract.html

18. Newman AM, Liu CL, Green MR, Gentles AJ, Feng W, Xu Y, et al. Robust enumeration of cell subsets from tissue expression profiles. Nat Methods. 2015;12:453–457. doi: 10.1038/nmeth.3337

19. Wolf FA, Angerer P, Theis FJ. SCANPY: large-scale single-cell gene expression data analysis. Genome Biol. 2018;19:15. doi: 10.1186/s13059-017-1382-0

20. Wolock SL, Lopez R, Klein AM. Scrublet: computational identification of cell doublets in single-cell transcriptomic data. Cell Syst. 2019;8:281–291.e9. doi: 10.1016/j.cels.2018.11.005

21. Korsunsky I, Millard N, Fan J, Slowikowski K, Zhang F, Wei K, et al. Fast, sensitive and accurate integration of single-cell data with Harmony. Nat Methods. 2019;16:1289–1296. doi: 10.1038/s41592-019-0619-0

22. Ritchie ME, Phipson B, Wu D, Hu Y, Law CW, Shi W, et al. limma powers differential expression analyses for RNA-sequencing and microarray studies. Nucleic Acids Res. 2015;43:e47. doi: 10.1093/nar/gkv007

23. Takeuchi T, Nomura Y, Tamita T, Nishikawa R, Kakinuma H, Kojima N, et al. Discovery of TP0597850: A selective, chemically stable, and slow tight-binding matrix metalloproteinase-2 inhibitor with a phenylbenzamide-pentapeptide hybrid scaffold. J Med Chem. 2023;66:822–836. doi: 10.1021/acs.jmedchem.2c01698

24. Eberhardt J, Santos-Martins D, Tillack AF, Forli S. AutoDock Vina 1.2.0: new docking methods, expanded force field, and Python bindings. J Chem Inf Model. 2021;61:3891–3898. doi: 10.1021/acs.jcim.1c00203

25. Eastman P, Swails J, Chodera JD, McGibbon RT, Zhao Y, Beauchamp KA, et al. OpenMM 7: rapid development of high performance algorithms for molecular dynamics. PLoS Comput Biol. 2017;13:e1005659. doi: 10.1371/journal.pcbi.1005659

26. Atilgan AR, Durell SR, Jernigan RL, Demirel MC, Keskin O, Bahar I. Anisotropy of fluctuation dynamics of proteins with an elastic network model. Biophys J. 2001;80:505–515. doi: 10.1016/S0006-3495(01)76033-X

27. Benjamini Y, Hochberg Y. Controlling the false discovery rate: a practical and powerful approach to multiple testing. J R Stat Soc B. 1995;57:289–300. doi: 10.1111/j.2517-6161.1995.tb02031.x

28. Buck Louis GM, Chen Z, Peterson CM, Hediger ML, Croughan MS, Sundaram R, et al. Persistent lipophilic environmental chemicals and endometriosis: the ENDO Study. Environ Health Perspect. 2012;120:811–816. doi: 10.1289/ehp.1104432

29. Pollack AZ, Krall JR, Kannan K, Buck Louis GM. Adipose to serum ratio and mixtures of persistent organic pollutants in relation to endometriosis: Findings from the ENDO Study. Environ Res. 2021;195:110732. doi: 10.1016/j.envres.2021.110732

30. Hamers T, Kamstra JH, Sonneveld E, Murk AJ, Kester MHA, Andersson PL, et al. In vitro profiling of the endocrine-disrupting potency of brominated flame retardants. Toxicol Sci. 2006;92:157–173. doi: 10.1093/toxsci/kfj187

31. Strongin AY, Collier I, Bannikov G, Marmer BL, Grant GA, Goldberg GI. Mechanism of cell surface activation of 72-kDa type IV collagenase. Isolation of the activated form of the membrane metalloprotease. J Biol Chem. 1995;270:5331–5338. doi: 10.1074/jbc.270.10.5331

32. Samartzis EP, Fink D, Stucki M, Imesch P. Doxycycline reduces MMP-2 activity and inhibits invasion of 12Z epithelial endometriotic cells as well as MMP-2 and -9 activity in primary endometriotic stromal cells in vitro. Reprod Biol Endocrinol. 2019;17:38. doi: 10.1186/s12958-019-0481-z

33. Braundmeier AG, Fazleabas AT, Lessey BA, Guo H, Toole BP, Nowak RA. Extracellular matrix metalloproteinase inducer regulates metalloproteinases in human uterine endometrium. J Clin Endocrinol Metab. 2006;91:2358–2365. doi: 10.1210/jc.2005-0601

34. Jin A, Chen H, Wang C, Tsang LL, Jiang X, Cai Z, et al. Elevated expression of CD147 in patients with endometriosis and its role in regulating apoptosis and migration of human endometrial cells. Fertil Steril. 2014;101:1681–1687.e1. doi: 10.1016/j.fertnstert.2014.02.007

35. Matsuzaki S, Canis M, Pouly JL, Darcha C. Soft matrices inhibit cell proliferation and inactivate the fibrotic phenotype of deep endometriotic stromal cells in vitro. Hum Reprod. 2016;31:541–553. doi: 10.1093/humrep/dev333

36. Stejskalová A, Fincke V, Nowak M, Schmidt Y, Borrmann K, von Wahlde MK, et al. Collagen I triggers directional migration, invasion and matrix remodeling of stroma cells in a 3D spheroid model of endometriosis. Sci Rep. 2021;11:4115. doi: 10.1038/s41598-021-83645-8

37. Zhu S, Wang A, Xu W, Hu L, Sun J, Wang X. The heterogeneity of fibrosis and angiogenesis in endometriosis revealed by single-cell RNA-sequencing. Biochim Biophys Acta Mol Basis Dis. 2023;1869:166602. doi: 10.1016/j.bbadis.2022.166602

38. Rodriguez Gutierrez D, Spalinger MR, Astourian A, Evrova O, Berclaz L, Hartmann M, et al. Endometrial stromal cells from endometriosis patients reflect lesion-type-specific heterogeneity. Cells. 2025;14:1891. doi: 10.3390/cells14231891

39. Zimmerman KD, Espeland MA, Langefeld CD. A practical solution to pseudoreplication bias in single-cell studies. Nat Commun. 2021;12:738. doi: 10.1038/s41467-021-21038-1

40. Squair JW, Gautier M, Kathe C, Anderson MA, James ND, Hutson TH, et al. Confronting false discoveries in single-cell differential expression. Nat Commun. 2021;12:5692. doi: 10.1038/s41467-021-25960-2

41. Kleshchevnikov V, Shmatko A, Dann E, Aivazidis A, King HW, Li T, et al. Cell2location maps fine-grained cell types in spatial transcriptomics. Nat Biotechnol. 2022;40:661–671. doi: 10.1038/s41587-021-01139-4

42. Varma S, Simon R. Bias in error estimation when using cross-validation for model selection. BMC Bioinformatics. 2006;7:91. doi: 10.1186/1471-2105-7-91

43. Santos-Martins D, Forli S, Ramos MJ, Olson AJ. AutoDock4Zn: An improved AutoDock force field for small-molecule docking to zinc metalloproteins. J Chem Inf Model. 2014;54:2371–2379. doi: 10.1021/ci500209e

44. Tamaresis JS, Irwin JC, Goldfien GA, Rabban JT, Burney RO, Nezhat C, et al. Molecular Classification of Endometriosis and Disease Stage Using High-Dimensional Genomic Data. NCBI Gene Expression Omnibus [dataset]. 2014. GSE51981. Available from: https://www.ncbi.nlm.nih.gov/geo/query/acc.cgi?acc=GSE51981

45. Bhat MA, Ghosh D. Homo sapiens whole genome expression microarray of endometrium obtained from fertile and Infertile women with stage IV ovarian endometriosis and without endometriosis. NCBI Gene Expression Omnibus [dataset]. 2019. GSE120103. Available from: https://www.ncbi.nlm.nih.gov/geo/query/acc.cgi?acc=GSE120103

46. Crispi S, Donizetti A, Piccolo M, Boccellino M, Quagliuolo L, Signorile P, et al. Endometriosis transcription profiling. NCBI Gene Expression Omnibus [dataset]. 2013. GSE25628. Available from: https://www.ncbi.nlm.nih.gov/geo/query/acc.cgi?acc=GSE25628

47. Tan Y, Flynn WF, Robson P, Luciano DE, Courtois ET. Single cell analysis of endometriosis reveals a coordinated transcriptional program driving immunotolerance and angiogenesis across eutopic and ectopic tissues. NCBI Gene Expression Omnibus [dataset]. 2022. GSE179640. Available from: https://www.ncbi.nlm.nih.gov/geo/query/acc.cgi?acc=GSE179640

48. Charnock-Jones DS. Euctopic and ectopic human endometrium (endometriosis). NCBI Gene Expression Omnibus [dataset]. 2008. GSE11691. Available from: https://www.ncbi.nlm.nih.gov/geo/query/acc.cgi?acc=GSE11691

49. Khan MA, Ghosh D, Sengupta J. Genome-wide expression analysis of autologous eutopic and ectopic endometrium from fertile Indian women with endometriosis. NCBI Gene Expression Omnibus [dataset]. 2012. GSE37837. Available from: https://www.ncbi.nlm.nih.gov/geo/query/acc.cgi?acc=GSE37837

50. Lawrenson K, Fonseca MA. A single-cell transcriptomic analysis of endometriosis. NCBI Gene Expression Omnibus [dataset]. 2022. GSE213216. Available from: https://www.ncbi.nlm.nih.gov/geo/query/acc.cgi?acc=GSE213216

51. Sarsenova M, Lawarde A, Pathare AD, Saare M, Modhukur V, Soplepmann P, et al. Endometriotic lesions exert distinct metabolic activity compared to paired eutopic endometrium at a single-cell level. NCBI Gene Expression Omnibus [dataset]. 2024. GSE247695. Available from: https://www.ncbi.nlm.nih.gov/geo/query/acc.cgi?acc=GSE247695

52. Huang X, Zhu H, Huang W, Pei T, Wu L. Single-cell Transcriptomics of Endometrial Cells from Patients with Minimal/mild Endometriosis. NCBI Gene Expression Omnibus [dataset]. 2023. GSE214411. Available from: https://www.ncbi.nlm.nih.gov/geo/query/acc.cgi?acc=GSE214411

53. Shih AJ, Adelson RP, Vashistha H, Khalili H, Nayyar A, Puran R, et al. Single cell analysis of menstrual endometrial tissues defines phenotypes associated with endometriosis. NCBI Gene Expression Omnibus [dataset]. 2022. GSE203191. Available from: https://www.ncbi.nlm.nih.gov/geo/query/acc.cgi?acc=GSE203191

